# Somatic Symptom Burden in Irritable Bowel Syndrome: The Roles of Emotional Processing, Illness Anxiety, and Perceived Stress

**DOI:** 10.64898/2026.12.18.26370887

**Authors:** Shirin Irani, Reyhaneh Akbari, Fahimeh Tourani-Farani

## Abstract

Objective. To examine how illness anxiety, perceived stress and four dimensions of emotional processing relate to somatic symptom frequency in adults with irritable bowel syndrome (IBS).

Methods. In a cross-sectional study at four clinics in Isfahan, Iran, we included 304 adults with Rome IV IBS. We modeled the six-item Brief Symptom Inventory somatic score (0–18) using additive linear regression adjusted for age, sex and IBS subtype. We used model-specific multiple imputation and HC3 standard errors. An exploratory analysis tested all four interactions between illness anxiety and emotional processing together.

Results. Mean age was 38.9 years and 77.0% were women. Five-point differences in illness anxiety and perceived stress corresponded to adjusted somatic score differences of 1.00 (95% CI 0.65 to 1.34) and 0.46 (0.09 to 0.82), respectively. Among 275 adults with complete model and severity scores, adjustment for IBS severity changed the illness anxiety estimate little. The stress interval then included zero. Emotional processing explained an additional 5.4% of observed score variance in 291 adults. The joint interaction test yielded χ²(4) = 13.78 (p = .008). No individual interaction met the Holm-adjusted threshold in that model.

Conclusion. Illness anxiety showed a consistent cross-sectional association with somatic symptom frequency. The exploratory results suggest that this association may vary with emotional processing, but attribution to a specific dimension remains uncertain.

## 1. Introduction

Irritable bowel syndrome (IBS) is a disorder of gut–brain interaction. Under Rome IV, it is defined by recurrent abdominal pain associated with defecation and/or changes in stool frequency or form (Drossman, 2016; Lacy et al., 2016). Rome V has since broadened the symptom definition and modified its frequency requirement (Corsetti et al., 2026). The present study used Rome IV, as stated in its recruitment protocol. In the Rome Foundation Global Epidemiology Study, Rome IV IBS prevalence was 4.1% among internet respondents and 1.5% among household respondents (Sperber et al., 2021). IBS has substantial quality-of-life and health-care consequences (Black & Ford, 2020). Bidirectional brain–gut communication provides a framework for understanding the contribution of psychological, neural and peripheral processes to IBS symptoms (Mayer et al., 2023).

Patients with IBS often report a range of bodily symptoms, including symptoms beyond the gastrointestinal tract. One study (Patel et al., 2015) found higher somatic symptom scores in patients with IBS than in other secondary-care patients and an association with bloating. Somatic symptom burden has also been associated with postprandial and overall IBS symptom severity (Black et al., 2020; Van Oudenhove et al., 2016). Anxiety and depression commonly accompany functional somatic syndromes (Henningsen et al., 2003; Midenfjord et al., 2019). Throughout this study, somatization refers to the somatic subscale of the Brief Symptom Inventory–18 (BSI-18), not a diagnosis of somatic symptom disorder or an inference that physical symptoms are medically unexplained or psychologically caused.

Perceived stress reflects the extent to which life is appraised as unpredictable, uncontrollable and taxing (Cohen et al., 1983). Stress-related processes may affect gastrointestinal motility, sensitivity and neuroendocrine function (Qin et al., 2014). In an exploratory clinical study, Akhlaq et al. (Akhlaq et al., 2025) reported an association between somatic symptoms and somatic stress responses in IBS; those measures and sampling differed from our study. We therefore examined whether perceived stress is associated with somatic symptom burden after accounting for illness anxiety and emotional processing.

Illness anxiety, or worry about having or developing a serious illness, is a second candidate correlate. Somatosensory amplification theory proposes that attention to and appraisal of bodily sensations can influence experienced symptoms (Barsky et al., 1988). Berens et al. (Berens et al., 2019) found that illness anxiety differentiated IBS from active inflammatory bowel disease, although many other distress measures did not differ between these symptomatic groups. Black et al. (Black et al., 2020) linked gastrointestinal symptom-specific anxiety and somatization to IBS severity; symptom-specific anxiety is related to, but not identical with, general illness worry.

The third candidate is emotional processing: the way affective states are experienced, tolerated, recognized, regulated, and communicated (Baker et al., 2007; Lane & Schwartz, 1987). Earlier research on functional gastrointestinal disorders linked alexithymia with treatment outcome (Porcelli et al., 2003). More recent work treats affective processing as multidimensional. Berens et al. (Berens et al., 2021) found that patients with IBS had deficits across six dimensions compared with matched controls, with the largest deficits in affect tolerance and the smallest in emotional experience. The Emotional Processing Questionnaire (EPQ-23) (Irani et al., 2026), evaluated in an Iranian non-clinical sample and an IBS sample, measures four empirically derived dimensions: Emotional Tolerance (Dimension A), the extent to which negative and often diffuse affect is experienced as overwhelming; Emotional Awareness and Differentiation (Dimension B), the ability to notice emotional states and to tell them apart from one another and from bodily arousal; Emotional Communication and Regulation (Dimension C), difficulties in reading and conveying emotion in relationships and in modulating emotional intensity; and Emotional Experience and Expression (Dimension D), restricted inner contact with emotion together with limited outward emotional expression. According to the scoring key used in this analysis, higher scores indicate greater impairment, and the letters are labels only; they do not imply a processing order.

Prior studies link emotional processing difficulties with bodily symptom reporting (Lane & Schwartz, 1987; Subic-Wrana et al., 2010). Multidimensional assessments distinguish several aspects of processing (Berens et al., 2021; Irani et al., 2026). It remains unclear how much information these dimensions add beyond illness worry and perceived stress in adults with IBS.

We examined whether illness anxiety and perceived stress were associated with somatic symptom frequency after accounting for age, sex, IBS subtype and emotional processing. We also assessed how much additional variation in somatic scores the four emotional processing dimensions explained together. Because the somatic score includes stomach upset, we examined the associations after adjusting for bowel symptom severity and, separately, after removing that item. We explored whether the association with illness anxiety varied across the four dimensions, without a prior hypothesis about any one dimension.

## 2. Methods

### 2.1. Design and recruitment

This cross-sectional study took place in four private gastroenterology clinics in Isfahan, Iran, from September through November 2026. Data collection followed the earlier validation of the Emotional Processing Questionnaire (EPQ) (Irani et al., 2026). This study used a later round of recruitment. Anonymous records precluded checking whether any individuals participated in both studies. We followed STROBE reporting guidance (von Elm et al., 2007). The study protocol was approved by the Ethics Committee of the University of Isfahan, Isfahan, Iran (approval code: IR.UI.REC.1405.178). All participants provided written informed consent prior to participation.

Participation was voluntary, and the confidentiality of participants’ information was maintained throughout the study. All procedures were conducted in accordance with the ethical principles of the Declaration of Helsinki.

Members of the research team were stationed in each clinic. After the routine visit, the gastroenterologist referred patients who met Rome IV criteria for IBS (Lacy et al., 2016) to the research team, who explained the study and checked eligibility. Inclusion criteria were age 18 years or older, the ability to read and write, and a gastroenterologist-confirmed Rome IV diagnosis of IBS. Exclusion criteria were another concurrent functional gastrointestinal disorder; severe depression or current treatment for depression; an acute crisis such as a recent suicide attempt, a severe financial or family crisis, or current bereavement or trauma; a known anxiety disorder, obsessive–compulsive disorder, or bipolar disorder; suspected psychotic symptoms; and careless or inattentive responding. Psychiatric exclusions were identified in a brief conversation between the patient and a research team member, not by a structured diagnostic interview. All participants gave written informed consent, and responses were collected anonymously. Eligible patients completed the questionnaire booklet, including the emotional processing items, full BSI-18, WI-7, PSS-10 and demographic form, individually in paper-and-pencil format at the clinic. IBS subtype (IBS with constipation [IBS-C], diarrhea [IBS-D], mixed bowel habits [IBS-M], or unclassified [IBS-U]) was recorded according to Rome IV. We analyzed only participants with IBS.

Recruitment ended when no additional participants could be enrolled. Preliminary analyses did not influence this decision. The sample size reflected the available clinic population.

### 2.2. Measures

#### Somatic symptoms

Participants completed the full Persian BSI-18 (Derogatis, 2001). Akhavan-Abiri and Shairi evaluated and adapted the Persian BSI-18 in a nonclinical Iranian sample (Akhavan Abiri & Shairi, 2020). We summed items 1, 4, 7, 10, 13 and 16, covering dizziness, chest pain, nausea or stomach upset, breathlessness, sensory symptoms and weakness. Higher raw scores indicate more frequent symptoms.

#### Illness anxiety

We assessed illness worry with the seven-item Whiteley Index (WI-7) (Fink et al., 1999). Previous research has examined graded response options for the Whiteley Index (Carstensen et al., 2020). In Iran, Akbari et al. translated and piloted a WI-7 with yes/no responses (Akbari et al., 2022), whereas Eslami et al. evaluated a 14-item Persian version with five response categories (Eslami et al., 2017). Our Persian WI-7 used five response categories per item (0–4). Higher summed scores (0–28) indicate greater illness worry.

Perceived stress during the past month was measured with the 10-item Perceived Stress Scale (PSS-10) (Cohen et al., 1983). Items are rated 0 (never) to 4 (very often). The four positively worded items (4, 5, 7, and 8) were reverse-scored before summing (range 0–40), as specified by the scale authors (Cohen & Williamson, 1988; Lee, 2012). Persian PSS-10 psychometric evidence is available (Maroufizadeh et al., 2014; Sharif-Nia et al., 2024).

#### Emotional processing

This was measured with the 23-item Emotional Processing Questionnaire (EPQ-23) (Irani et al., 2026). Items are rated from 1 (strongly disagree) to 5 (strongly agree) and summed within four subscales: Dimension A, Emotional Tolerance (7 items, range 7–35); Dimension B, Emotional Awareness and Differentiation (5 items, 5–25); Dimension C, Emotional Communication and Regulation (6 items, 6–30); and Dimension D, Emotional Experience and Expression (5 items, 5–25). Higher scores indicate greater impairment. We mapped 23 of the 26 recorded items to the four published dimensions.

#### IBS symptom severity

We assessed symptom severity using the Irritable Bowel Syndrome Severity Scoring System (IBS-SSS) (Francis et al., 1997). Previous studies in Iran have used the IBS-SSS in clinical and psychological research (Akbari et al., 2026; Gholamrezaei et al., 2011; Naseri et al., 2021). The five components assess abdominal pain intensity, pain frequency, abdominal distension, dissatisfaction with bowel habits and interference with daily life. We multiplied the number of days with abdominal pain in the preceding 10 days by 10 and summed the five component scores (0–100 each). Total scores range from 0 to 500, with higher scores indicating more severe symptoms. We required complete responses to all five components and used the total as a continuous covariate per 100 points in sensitivity analyses.

Age (years), sex, education (1 = below diploma, 2 = diploma, 3 = upper diploma, 4 = bachelor’s, 5 = master’s, 6 = doctorate), marital status (single, divorced, widowed, married), IBS subtype, and disease duration (months) were recorded.

### 2.3. Statistical analysis

Data preparation. Scale scores were computed from item responses. When no more than 20% of a scale’s items were missing (for example, one of six somatization items or two of ten PSS items), the score was prorated as the mean of the answered items multiplied by the number of items.

Otherwise, the score was set to missing. Sex was coded as a factor with female as the reference, IBS subtype was dummy-coded with IBS-C as the reference, and marital status was coded with single as the reference. We centered age, WI-7 and all four EPQ scores at available adult means before forming products (Aiken & West, 1991).

We summarized available observations and estimated pairwise Spearman correlations. We assessed scale consistency with Cronbach’s alpha, item–rest correlations and, where permutation analysis supported a single component, model-based omega.

Our main linear regression estimated additive associations of WI-7, PSS-10 and all four EPQ scores with the BSI-18 somatic score, adjusting for age, sex and IBS subtype. In a separate exploratory model, we entered all four WI-7 × EPQ products together. We estimated the WI-7 slope at the mean and one SD above and below the mean of each dimension while holding the others at their means (Bauer & Curran, 2005).

Assuming missingness at random conditional on the observed model variables, we imputed scale scores and subtype jointly. The conditional outcome model retained all interaction terms in each analysis model during predictor updates, following the principle of substantive model compatibility (Bartlett et al., 2015). Four chains yielded 1,000 completed datasets per model. We combined regression coefficients and HC3 covariance matrices (Long & Ervin, 2000) using Rubin’s rules. All regression intervals use large-sample 95% limits. Tests were two-sided. The reported intervals are pointwise and do not account for the exploratory modeling process.

We developed the analysis after preliminary modeling. The main model addresses the study’s central question, and all interaction analyses are exploratory. We used a four-degree-of-freedom Wald test for the products together. For comparison, we fitted four models retaining all main effects and adding one product at a time. We applied Holm correction separately to the four product tests in each specification, using a familywise threshold of .05. These corrections do not account for earlier model exploration.

We repeated the additive analysis on observed scores and estimated the change in explained variance as we added worry and stress, the EPQ dimensions and finally the four interactions. We compared models on the same participants before and after adding item-derived IBS severity or sociodemographic covariates. Further checks addressed scoring, influence, curvature, omission of the nausea or stomach upset item and exclusion of records without any scorable psychological measure.

## 3. Results

### 3.1. Participants and scale properties

Participant flow is shown in Fig. 1. Four hundred booklets were distributed (100 per clinic) to patients referred by the gastroenterologists, and 375 were returned (93.8%). Thirty-five booklets were excluded as invalid because they were abandoned partway through or the answers were defaced or unusable, leaving 340. A further 30 patients were excluded after the interview: 5 for severe depression or current treatment for depression, 5 for an acute crisis, 2 for an anxiety disorder, 4 for obsessive–compulsive disorder, 2 for bipolar disorder, 3 for suspected psychotic symptoms, and 9 for careless or inattentive responding. Of the 310 remaining records, five had ages below 18 and one lacked age. We excluded all six before scoring or imputation. The analytic cohort included 304 documented adults (76.0% of booklets distributed).

**Fig. 1.**
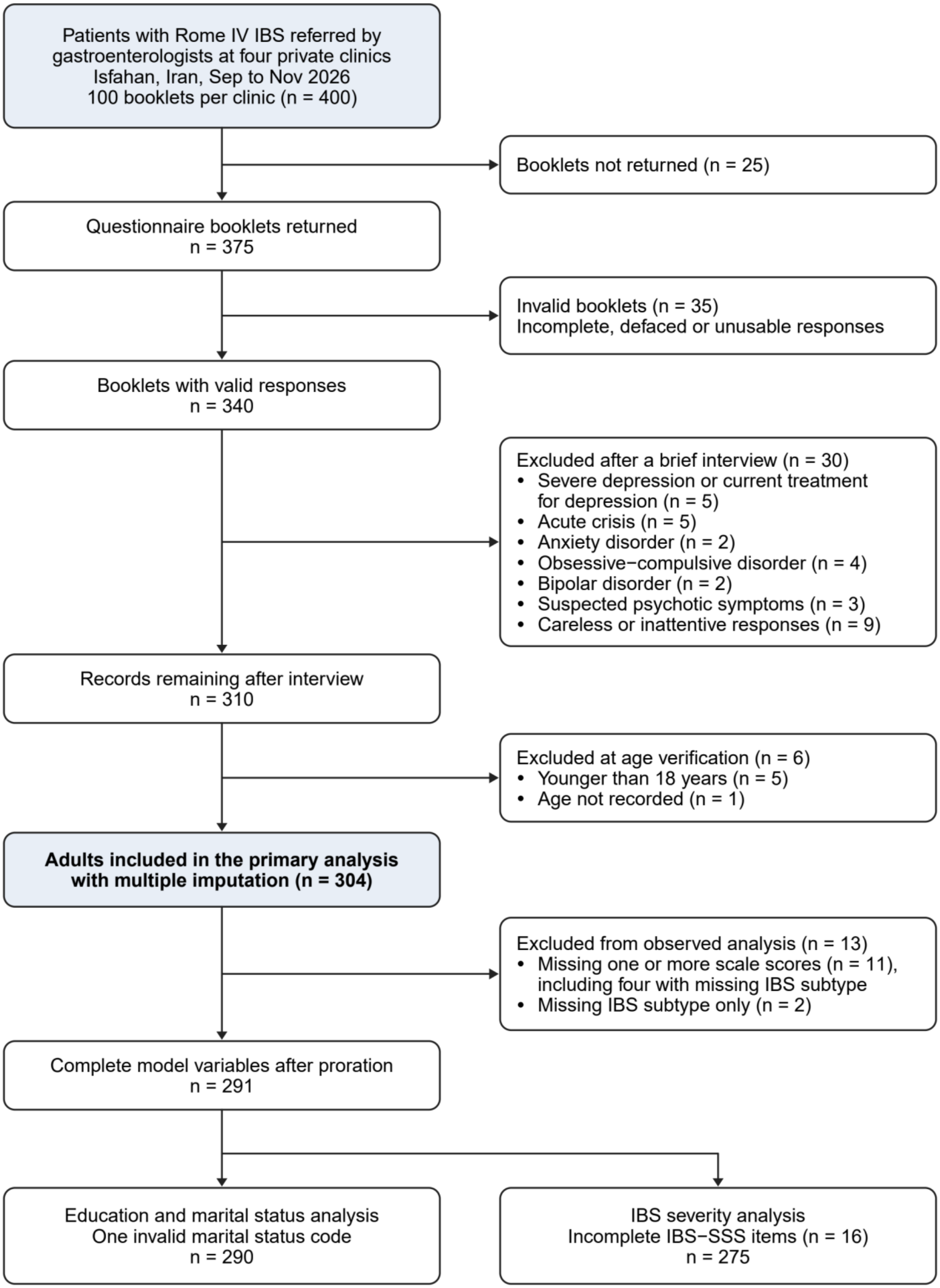
Recruitment and analysis populations. Both sensitivity analyses draw from the same 291 adults with observed model variables. Their samples overlap.

The 304 adults had a mean age of 38.88 years (SD 11.95, range 18–78), and 234 (77.0%) were women. Diarrhea was the most frequent subtype (114 of 298 classified). Of the 304 adults, 291 (95.7%) had all model variables after proration and 216 had complete scored items and covariates. Four records contained demographic data without responses to any scored item. All case numbers were distinct.

The mean somatic score was 7.08 (SD 4.28, Table 1). Cronbach’s α was .804 for somatic symptoms, .867 for illness anxiety and .838 for stress. For EPQ dimensions A through D, α was .869, .878, .793 and .682, respectively. Two components emerged for stress, with the four positively worded items clustering together after reverse scoring.

**Table 1.** Clinical characteristics and questionnaire scores

| **Variable** | **n** | **Miss.** | **Mean** | **SD** | **Med.** | **Min** | **Max** | **α** |
|---|---|---|---|---|---|---|---|---|
| Somatization (BSI-18) | 299 | 5 | 7.08 | 4.28 | 7.00 | 0 | 18 | 0.80 |
| Illness anxiety (WI-7) | 298 | 6 | 10.93 | 6.90 | 9.00 | 0 | 28 | 0.87 |
| Perceived stress (PSS-10) | 298 | 6 | 19.72 | 7.19 | 19.50 | 0 | 38 | 0.84 |
| Dimension A | 297 | 7 | 20.18 | 7.64 | 20.00 | 7 | 35 | 0.87 |
| Dimension B | 298 | 6 | 12.57 | 5.84 | 11.25 | 5 | 25 | 0.88 |
| Dimension C | 297 | 7 | 15.40 | 6.13 | 15.00 | 6 | 30 | 0.79 |
| Dimension D | 298 | 6 | 13.28 | 4.93 | 13.00 | 5 | 25 | 0.68 |
| Age (years) | 304 | 0 | 38.88 | 11.95 | 38.00 | 18 | 78 | — |
| Disease duration (months) | 289 | 15 | 73.63 | 91.17 | 42.00 | 1 | 640 | — |
| IBS-SSS | 287 | 17 | 232.90 | 107.56 | 230 | 0 | 490 | — |

N = 304. Miss. = missing. Med. = median. IBS-SSS uses complete item responses. Alpha uses complete items within each scale. A = emotional tolerance, B = awareness and differentiation, C = communication and regulation, D = experience and expression. Higher EPQ scores indicate greater difficulty.

Of 284 records with both a stored total and all severity items, 26 totals differed from the item sum. Recalculation recovered three previously missing totals. We treated 17 incomplete item sets as missing, including 16 with a stored total. Mean severity was 232.90 (SD 107.56) among 287 adults.

### 3.2. Adjusted associations

Somatic scores correlated with illness anxiety (ρ = .496), difficulty tolerating emotions (.470) and stress (.439). The EPQ dimensions correlated at .542 to .669. In the pooled additive model, a five-point higher illness anxiety score corresponded to a 1.00-point higher somatic score (95% CI 0.65 to 1.34). The corresponding difference for stress was 0.46 (0.09 to 0.82). Estimates were similar among the 291 adults with observed model variables (Table 2).

**Table 2.** Adjusted differences in somatic score in the additive model

| **Term** | **Pooled B (95% CI)** | **HC3 SE** | **Observed B (95% CI)** |
|---|---|---|---|
| Intercept | 5.168 (3.617, 6.718) | 0.791 | 5.312 (3.754, 6.870) |
| A. Tolerance | 0.074 (−0.007, 0.154) | 0.041 | 0.069 (−0.012, 0.150) |
| B. Awareness | 0.085 (−0.018, 0.189) | 0.053 | 0.087 (−0.017, 0.190) |
| C. Communication | −0.020 (−0.118, 0.078) | 0.050 | −0.024 (−0.123, 0.075) |
| D. Expression | 0.085 (−0.020, 0.190) | 0.054 | 0.105 (0.001, 0.209) |
| Illness anxiety | 0.199 (0.130, 0.268) | 0.035 | 0.201 (0.132, 0.271) |
| Perceived stress | 0.091 (0.018, 0.165) | 0.037 | 0.084 (0.010, 0.158) |
| Age, years | −0.021 (−0.055, 0.013) | 0.017 | −0.022 (−0.057, 0.012) |
| Male vs female | −0.977 (−1.888, −0.066) | 0.465 | −0.962 (−1.881, −0.043) |
| IBS-D vs IBS-C | 0.889 (−0.116, 1.894) | 0.513 | 0.901 (−0.110, 1.912) |
| IBS-M vs IBS-C | −0.341 (−1.463, 0.780) | 0.572 | −0.363 (−1.483, 0.758) |
| IBS-U vs IBS-C | 0.309 (−1.014, 1.631) | 0.675 | 0.273 (−1.087, 1.633) |

Pooled n = 304 across 1,000 imputations. Observed n = 291. Both analyses use HC3. Age, illness anxiety and all EPQ scores are centered at available adult means. The intercept refers to women with IBS-C at those means and zero stress. IBS-C = constipation, IBS-D = diarrhea, IBS-M = mixed, IBS-U = unclassified.

On observed scores, age, sex and subtype explained 4.2% of the variance. Adding illness anxiety and stress increased this to 34.0%. The four EPQ dimensions together increased it to 39.4% (HC3 Wald χ²(4) = 19.56, p < .001). In the pooled additive model, each individual EPQ coefficient had a 95% interval spanning zero.

### 3.3. Exploratory interactions

In the simultaneous model the four products were jointly associated with somatic scores (pooled Wald χ²(4) = 13.78, p = .008). On observed scores they explained an additional 3.1 percentage points of variance (χ²(4) = 15.54, p = .004).

For dimensions A through D, the pooled changes in the illness anxiety slope per EPQ point were 0.0006, −0.0051, 0.0138 and 0.0121, respectively. The corresponding Holm-adjusted p values were .891, .836, .143 and .225 (Fig. 2).

**Fig. 2.**
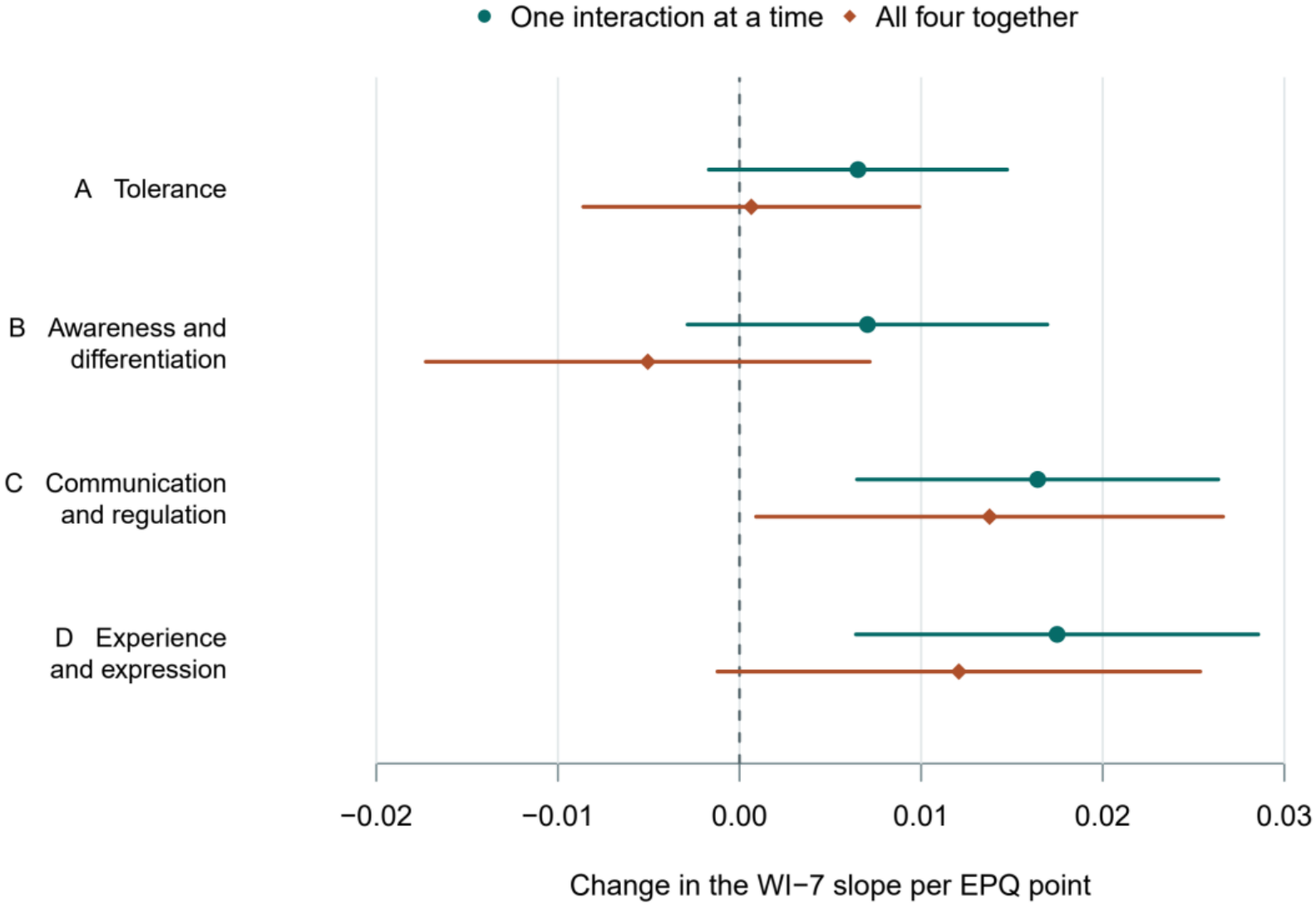
Change in the illness anxiety slope per one-point increase in each EPQ dimension. Circles show estimates from four separate models. Diamonds show estimates from the simultaneous model. Bars are pointwise 95% intervals from pooled HC3 covariance estimates (304 adults). The vertical line marks zero.

When the models included one interaction at a time, positive interactions for communication and regulation (C) and experience and expression (D) met the Holm threshold (adjusted p = .005 and .006). These models allow each product to capture variation shared with the other products.

### 3.4. Sensitivity analyses

Among 275 adults, adjustment for IBS severity changed the illness anxiety coefficient from 0.210 to 0.204 and the stress coefficient from 0.079 to 0.069 (95% CI −0.002 to 0.140, Table 3). Each 100-point increase in severity corresponded to 0.99 additional somatic points (0.58 to 1.40). After removing nausea or stomach upset, the estimated coefficients were 0.168 for illness anxiety and 0.062 for stress (n = 278).

**Table 3.** Sensitivity to adjustment for IBS severity

| **Term** | **Without severity** | **With severity** |
|---|---|---|
| Illness anxiety | 0.210 (0.137, 0.283) | 0.204 (0.133, 0.274) |
| Perceived stress | 0.079 (0.003, 0.154) | 0.069 (−0.002, 0.140) |
| A. Tolerance | 0.065 (−0.020, 0.150) | 0.039 (−0.046, 0.125) |
| B. Awareness | 0.074 (−0.030, 0.178) | 0.078 (−0.022, 0.179) |
| C. Communication | −0.025 (−0.131, 0.081) | −0.034 (−0.136, 0.069) |
| D. Expression | 0.117 (0.009, 0.226) | 0.112 (0.009, 0.216) |
| IBS-SSS per 100 points | — | 0.988 (0.579, 1.397) |

Unstandardized B (95% HC3 CI) on identical observations (n = 275). Both models also include age, sex and subtype. Estimates per one questionnaire point unless specified.

The maximum variance inflation factor was 2.47. Fifteen observations exceeded Cook’s distance of 4/291. Five squared terms contributed little evidence of curvature (χ²(5) = 3.73, p = .588). The illness anxiety estimate remained positive across the scoring and covariate checks. Omitting four records with no scorable psychological measures after imputation changed both focal estimates by less than 0.001.

## 4. Discussion

In this Iranian sample of adults with irritable bowel syndrome, participants who reported greater illness anxiety and perceived stress also reported more frequent bodily symptoms. Symptoms outside the gastrointestinal tract are common in IBS and have been associated with poorer quality of life (Ohlsson, 2022). The association with illness anxiety persisted after adjustment for IBS severity and, in a separate analysis, after removal of the item on nausea or stomach upset.

Extending earlier work on affective processing in IBS (Berens et al., 2021), the four emotional processing dimensions together explained additional variation in somatic symptoms beyond illness anxiety, perceived stress, age, sex and IBS subtype. Exploratory analyses suggested that the association between illness anxiety and somatic symptoms varied across emotional processing profiles, although we could not attribute this pattern to any one dimension.

### 4.1. Illness anxiety and symptoms beyond the gut

A person who fears that a bodily sensation signals serious illness may attend to it more closely and notice it more often. This account of somatosensory amplification (Barsky et al., 1988) offers one possible explanation for the association we observed. Earlier work found greater illness anxiety in patients with IBS than in those with inflammatory bowel disease even after accounting for symptom activity (Berens et al., 2019). A five-point difference in illness anxiety corresponded to about one point on the 0–18 somatic scale before and after severity adjustment.

The association also persisted when we removed the item most likely to overlap with IBS symptoms. The remaining items concerned dizziness, chest pain, breathlessness, sensory disturbances and weakness. Any of these experiences could itself prompt concern about illness. The questionnaire measured symptom frequency and provides no basis for judging whether a symptom had a medical explanation.

### 4.2. Perceived stress and bowel symptoms

Bowel symptoms can disrupt work, travel and social plans, making daily life feel less predictable. Stress may in turn alter gut function and sensitivity to visceral sensations (Akhlaq et al., 2025; Mayer et al., 2023; Qin et al., 2014). In a study that sampled daily experiences repeatedly, patients with IBS reported more abdominal pain at moments of higher stress. Neither stress nor pain reliably predicted the other at the next assessment (Vork et al., 2020). In our study, the estimated association between perceived stress and somatic symptoms weakened only slightly after adjustment for bowel symptom severity. The confidence interval then included zero. These estimates are compatible with a modest association, but they leave uncertainty about how much stress adds once bowel symptom severity is taken into account.

### 4.3. What emotional processing adds to illness anxiety and stress

Research in IBS has linked somatic symptom burden to gastrointestinal complaints (Patel et al., 2015; Van Oudenhove et al., 2016) and documented associations between bodily symptoms and psychological distress (Henningsen et al., 2003; Midenfjord et al., 2019). One way to understand these associations is to ask how people recognize, tolerate and communicate what they feel. A multicenter study found differences between patients with IBS and healthy controls across six aspects of affective processing (Berens et al., 2021). Research in Iran identified four dimensions of emotional processing in clinical and nonclinical samples (Irani et al., 2026). We examined their joint contribution within an IBS sample.

Adding the four dimensions increased the proportion of variance explained from 34.0% to 39.4% among the 291 adults with observed model variables. This gain of 5.4 percentage points illustrates the distinction between emotional distress and emotional processing. Two people may report similar levels of stress yet differ in how readily they can identify what they feel, tolerate it or describe it to someone else.

A related study of patients with moderate to severe IBS found that alexithymia was closely linked to anxiety about gastrointestinal sensations (Porcelli et al., 2014). That study examined IBS severity. Our measures addressed a broader concern about illness and a wider range of bodily symptoms. Someone who finds it difficult to identify fear may notice the physical sensations accompanying it before recognizing the emotion. We did not assess how participants interpreted individual sensations, so this explanation remains a hypothesis.

### 4.4. Does the association with illness anxiety vary with emotional processing?

In separate analyses, the association between illness anxiety and somatic symptoms was stronger among people who reported greater difficulties communicating and regulating emotions and among those who reported greater difficulties experiencing and expressing emotions. Putting a distressing sensation into words may help a person seek support and consider several explanations for what they are feeling. This possibility remains untested.

The four emotional processing scores were correlated. As a result, each separate analysis could reflect difficulties shared across several dimensions. When we considered all four interactions together, the pattern remained evident overall, but no individual interaction met the threshold after correction for multiple testing. The study could not distinguish a shared difficulty from several more specific associations. Because the interaction analyses followed preliminary modeling, the findings warrant replication in an independent sample with hypotheses specified in advance.

### 4.5. Clinical implications

A bowel symptom score alone may leave important concerns unaddressed. Asking patients which sensations trouble them most, what they fear those sensations mean and how they describe them to others may help identify concerns they have difficulty raising. These questions should complement appropriate medical assessment. Clinical guidelines recognize gut-directed psychological therapies for IBS (Vasant et al., 2021), and a randomized trial evaluated emotional awareness and expression training for IBS (Thakur et al., 2017). Whether emotional processing scores can help identify who benefits from a particular treatment remains unknown.

### 4.6. Strengths, limitations and future research

Gastroenterologists confirmed Rome IV diagnoses at four clinics. Recalculating IBS severity from individual responses resolved discrepancies in the recorded totals. Severity comparisons used identical samples.

The cross-sectional design precludes conclusions about temporal order. Reliance on self-report may have inflated associations through shared reporting tendencies. The frequency response options used for the BSI-18 limit comparisons with standard distress ratings. Positively worded stress items clustered together, possibly because of their wording, so we interpreted the PSS-10 total as a broad measure of perceived stress. Differences in reliability across emotional processing dimensions may have made their individual associations harder to distinguish.

Multiple imputation assumed conditional normality of continuous scores and missingness at random. Estimates changed little when we omitted the four records without scorable psychological measures, but selective nonresponse remains possible. The severity analysis required complete severity items. Clinic identifiers were unavailable, so HC3 standard errors could not account for potential clustering within clinics. Interview screening, recruitment from private clinics and the predominance of women may limit generalizability. Anonymous records also prevented us from ruling out participant overlap with the earlier EPQ validation study.

Repeated assessments could clarify whether a person reports more bodily symptoms on days when illness worry is unusually high, whether symptoms tend to precede increases in worry, or both.

Recording emotional experiences and bodily sensations together would also help test whether the ability to identify and communicate emotions changes these associations over time.

## 5. Conclusion

Among adults with IBS, illness worry remained associated with more frequent bodily symptoms after accounting for bowel symptom severity. The four emotional processing dimensions together explained additional variation beyond worry and perceived stress. The exploratory finding that the worry–symptom association varied across emotional processing scores warrants replication before any individual dimension is used to distinguish patient groups.

## Data availability

Individual-level data are not publicly available owing to participant confidentiality and the conditions of informed consent. Aggregate results are reported in the article. Additional statistical analyses and analysis code are intended to be made available with a subsequent version of the manuscript.

## Declaration of generative AI and AI-assisted technologies in the writing process

The authors used OpenAI ChatGPT to assist with improve the readability and language of the manuscript. The authors reviewed and edited the content as needed and take full responsibility for the content of the published article.

## CRediT authorship contribution statement

Shirin Irani: Conceptualization, Investigation, Data curation, Methodology, Writing – review & editing.

Reyhaneh Akbari: Conceptualization, Methodology, Supervision, Writing – original draft, Writing – review & editing, Project administration.

Fahimeh Tourani-Farani: Formal analysis, Methodology (statistical methods), Validation, Writing – review & editing.

## Acknowledgements

We thank the participants for the time they devoted to the study and for sharing their experiences of living with irritable bowel syndrome.

## References

1. Aiken, L. S., & West, S. G. (1991). Multiple regression: Testing and interpreting interactions. Sage.

2. Akbari, M., Seydavi, M., Zamani, E., Nikčević, A. V., & Spada, M. M. (2022). The Persian COVID-19 Anxiety Syndrome Scale (C-19ASS): Psychometric properties in a general community sample of Iranians. Clinical Psychology & Psychotherapy, 29(3), 906–921. 10.1002/cpp.2686

3. Akbari, R., Dehghani-Arani, F., Honar, M., Shahmansouri, N., & Rezayat, E. (2026). Attention bias patterns toward bodily signals in patients with irritable bowel syndrome, individuals with high-anxiety, and a healthy control group. Applied Psychological Research, 17(2), 111–130. https://japr.ut.ac.ir/article_105666_en.html

4. Akhavan Abiri, F., & Shairi, M. R. (2020). Short forms of symptom checklist (SCL): Investigation of validity & reliability. Clinical Psychology and Personality, 18(1), 137–162. https://www.researchgate.net/publication/344252152_Short_Forms_of_Symptom_Checkli st_SCL_Investigation_of_validity_Reliability

5. Akhlaq, S., Kazmi, N., Kazmi, S. M. H., Atiq, M., Hussain, S., Bajwa, A., Ahad, A., Akhtar, M. Y., Akhlaq, K., & Rizwan, M. (2025). Somatization symptomology and its association with stress in patients with irritable bowel syndrome. PLOS ONE, 20(1), e0312506. 10.1371/journal.pone.0312506

6. Baker, R., Thomas, S., Thomas, P. W., & Owens, M. (2007). Development of an emotional processing scale. Journal of Psychosomatic Research, 62(2), 167–178. 10.1016/j.jpsychores.2006.09.005

7. Barsky, A. J., Goodson, J. D., Lane, R. S., & Cleary, P. D. (1988). The amplification of somatic symptoms. Psychosomatic Medicine, 50(5), 510–519. 10.1097/00006842-198809000-00007

8. Bartlett, J. W., Seaman, S. R., White, I. R., & Carpenter, J. R. (2015). Multiple imputation of covariates by fully conditional specification: Accommodating the substantive model. Statistical Methods in Medical Research, 24(4), 462–487. 10.1177/0962280214521348

9. Bauer, D. J., & Curran, P. J. (2005). Probing interactions in fixed and multilevel regression: Inferential and graphical techniques. Multivariate Behavioral Research, 40(3), 373–400. 10.1207/s15327906mbr4003_5

10. Berens, S., Schaefert, R., Baumeister, D., Gauss, A., Eich, W., & Tesarz, J. (2019). Does symptom activity explain psychological differences in patients with irritable bowel syndrome and inflammatory bowel disease? Results from a multi-center cross-sectional study. Journal of Psychosomatic Research, 126, 109836. 10.1016/j.jpsychores.2019.109836

11. Berens, S., Schaefert, R., Ehrenthal, J. C., Baumeister, D., Eich, W., & Tesarz, J. (2021). Different dimensions of affective processing in patients with irritable bowel syndrome: A multi- center cross-sectional study. Frontiers in Psychology, 12, 625381. 10.3389/fpsyg.2021.625381

12. Black, C. J., & Ford, A. C. (2020). Global burden of irritable bowel syndrome: Trends, predictions and risk factors. Nature Reviews Gastroenterology & Hepatology, 17(8), 473–486. 10.1038/s41575-020-0286-8

13. Black, C. J., Yiannakou, Y., Houghton, L. A., Shuweihdi, F., West, R., Guthrie, E., & Ford, A. C. (2020). Anxiety-related factors associated with symptom severity in irritable bowel syndrome. Neurogastroenterology & Motility, 32(8), e13872. 10.1111/nmo.13872

14. Carstensen, T. B. W., Ørnbøl, E., Fink, P., Pedersen, M. M., Jørgensen, T., Dantoft, T. M., Benros, M. E., & Frostholm, L. (2020). Detection of illness worry in the general population: A specific item on illness rumination improves the Whiteley Index. Journal of Psychosomatic Research, 138, 110245. 10.1016/j.jpsychores.2020.110245

15. Cohen, S., Kamarck, T., & Mermelstein, R. (1983). A global measure of perceived stress. Journal of Health and Social Behavior, 24(4), 385–396. 10.2307/2136404

16. Cohen, S., & Williamson, G. M. (1988). Perceived stress in a probability sample of the United States. In S. Spacapan & S. Oskamp (Eds.), The social psychology of health (pp. 31–67). Sage.

17. Corsetti, M., Shin, A., Lacy, B. E., Cash, B. D., Simrén, M., Schmulson, M. J., Hou, X., & Lembo, A. (2026). Bowel disorders. Gastroenterology, 170(6), 1261–1282. 10.1053/j.gastro.2026.02.003

18. Derogatis, L. R. (2001). BSI 18: Brief Symptom Inventory 18—Administration, scoring, and procedures manual. NCS Pearson.

19. Drossman, D. A. (2016). Functional gastrointestinal disorders: History, pathophysiology, clinical features, and Rome IV. Gastroenterology, 150(6), 1262–1279. 10.1053/j.gastro.2016.02.032

20. Eslami, M., Ahmadipour, H., & Bagheri, F. (2017). Psychometric properties of the Persian version of Whiteley Index. Russian Open Medical Journal, 6(3), e0307. 10.15275/rusomj.2017.0307

21. Fink, P., Ewald, H., Jensen, J., Sørensen, L., Engberg, M., Holm, M., & Munk-Jørgensen, P. (1999). Screening for somatization and hypochondriasis in primary care and neurological in-patients: A seven-item scale for hypochondriasis and somatization. Journal of Psychosomatic Research, 46(3), 261–273. 10.1016/S0022-3999(98)00092-0

22. Francis, C. Y., Morris, J., & Whorwell, P. J. (1997). The irritable bowel severity scoring system: A simple method of monitoring irritable bowel syndrome and its progress. Alimentary Pharmacology & Therapeutics, 11(2), 395–402. 10.1046/j.1365-2036.1997.142318000.x

23. Gholamrezaei, A., Zolfaghari, B., Farajzadegan, Z., Nemati, K., Daghaghzadeh, H., Tavakkoli, H., & Emami, M. H. (2011). Linguistic validation of the Irritable Bowel Syndrome-Quality of Life Questionnaire for Iranian patients. Acta Medica Iranica, 49(6), 390–395. https://pubmed.ncbi.nlm.nih.gov/21874644/

24. Henningsen, P., Zimmermann, T., & Sattel, H. (2003). Medically unexplained physical symptoms, anxiety, and depression: A meta-analytic review. Psychosomatic Medicine, 65(4), 528–533. 10.1097/01.PSY.0000075977.90337.E7

25. Irani, S., Akrami, N., Moosavi, Z., Kazemi, I., & Izadikhah, Z. (2026). Psychometric properties of emotional processing questionnaire in irritable bowel syndrome patients and non-clinical population. Journal of Fundamentals of Mental Health, 28(1), 1–10. 10.22038/JFMH.2025.84805.3195

26. Lacy, B. E., Mearin, F., Chang, L., Chey, W. D., Lembo, A. J., Simren, M., & Spiller, R. (2016). Bowel disorders. Gastroenterology, 150(6), 1393–1407. 10.1053/j.gastro.2016.02.031

27. Lane, R. D., & Schwartz, G. E. (1987). Levels of emotional awareness: A cognitive- developmental theory and its application to psychopathology. American Journal of Psychiatry, 144(2), 133–143. 10.1176/ajp.144.2.133

28. Lee, E.-H. (2012). Review of the psychometric evidence of the Perceived Stress Scale. Asian Nursing Research, 6(4), 121–127. 10.1016/j.anr.2012.08.004

29. Long, J. S., & Ervin, L. H. (2000). Using heteroscedasticity consistent standard errors in the linear regression model. The American Statistician, 54(3), 217–224. 10.1080/00031305.2000.10474549

30. Maroufizadeh, S., Zareiyan, A., & Sigari, N. (2014). Reliability and validity of Persian version of perceived stress scale (PSS-10) in adults with asthma. Archives of Iranian Medicine, 17(5), 361–365. https://pubmed.ncbi.nlm.nih.gov/24784866/

31. Mayer, E. A., Ryu, H. J., & Bhatt, R. R. (2023). The neurobiology of irritable bowel syndrome. Molecular Psychiatry, 28(4), 1451–1465. 10.1038/s41380-023-01972-w

32. Midenfjord, I., Polster, A., Sjövall, H., Törnblom, H., & Simrén, M. (2019). Anxiety and depression in irritable bowel syndrome: Exploring the interaction with other symptoms and pathophysiology using multivariate analyses. Neurogastroenterology & Motility, 31(8), e13619. 10.1111/nmo.13619

33. Naseri, K., Dabiri, H., Rostami-Nejad, M., Yadegar, A., Houri, H., Olfatifar, M., Sadeghi, A., Saadati, S., Ciacci, C., Iovino, P., & Zali, M. R. (2021). Influence of low FODMAP-gluten free diet on gut microbiota alterations and symptom severity in Iranian patients with irritable bowel syndrome. BMC Gastroenterology, 21, 292. 10.1186/s12876-021-01868-5

34. Ohlsson, B. (2022). Extraintestinal manifestations in irritable bowel syndrome: A systematic review. Therapeutic Advances in Gastroenterology, 15, 17562848221114558. 10.1177/17562848221114558

35. Patel, P., Bercik, P., Morgan, D. G., Bolino, C., Pintos-Sanchez, M. I., Moayyedi, P., & Ford, A. C. (2015). Irritable bowel syndrome is significantly associated with somatisation in 840 patients, which may drive bloating. Alimentary Pharmacology & Therapeutics, 41(5), 449–458. 10.1111/apt.13074

36. Porcelli, P., Bagby, R. M., Taylor, G. J., De Carne, M., Leandro, G., & Todarello, O. (2003). Alexithymia as predictor of treatment outcome in patients with functional gastrointestinal disorders. Psychosomatic Medicine, 65(5), 911–918. 10.1097/01.PSY.0000089064.13681.3B

37. Porcelli, P., De Carne, M., & Leandro, G. (2014). Alexithymia and gastrointestinal-specific anxiety in moderate to severe irritable bowel syndrome. Comprehensive Psychiatry, 55(7), 1647– 1653. 10.1016/j.comppsych.2014.05.022

38. Qin, H.-Y., Cheng, C.-W., Tang, X.-D., & Bian, Z.-X. (2014). Impact of psychological stress on irritable bowel syndrome. World Journal of Gastroenterology, 20(39), 14126–14131. 10.3748/wjg.v20.i39.14126

39. Sharif-Nia, H., Froelicher, E. S., Hoseinzadeh, E., Kaveh, O., Fatehi, R., & Nowrozi, P. (2024). Assessing the validity and reliability of the 10-item Persian version of the perceived stress scale in post-surgery patients. Frontiers in Psychiatry, 15, 1402122. 10.3389/fpsyt.2024.1402122

40. Sperber, A. D., Bangdiwala, S. I., Drossman, D. A., Ghoshal, U. C., Simren, M., Tack, J., Whitehead, W. E., Dumitrascu, D. L., Fang, X., Fukudo, S., Kellow, J., Okeke, E., Quigley, E. M. M., Schmulson, M., Whorwell, P., Archampong, T., Adibi, P., Andresen, V., Benninga, M. A., Bonaz, B., Bor, S., Fernandez, L. B., Choi, S. C., Corazziari, E. S., Francisconi, C., Hani, A., Lazebnik, L., Lee, Y. Y., Mulak, A., Rahman, M. M., Santos, J., Setshedi, M., Syam, A. F., Vanner, S., Wong, R. K., Lopez-Colombo, A., Costa, V., Dickman, R., Kanazawa, M., Keshteli, A. H., Khatun, R., Maleki, I., Poitras, P., Pratap, N., Stefanyuk, O., Thomson, S., Zeevenhooven, J., & Palsson, O. S. (2021). Worldwide prevalence and burden of functional gastrointestinal disorders, results of Rome Foundation Global Study. Gastroenterology, 160(1), 99–114.e113. 10.1053/j.gastro.2020.04.014

41. Subic-Wrana, C., Beutel, M. E., Knebel, A., & Lane, R. D. (2010). Theory of mind and emotional awareness deficits in patients with somatoform disorders. Psychosomatic Medicine, 72(4), 404–411. 10.1097/PSY.0b013e3181d35e83

42. Thakur, E. R., Holmes, H. J., Lockhart, N. A., Carty, J. N., Ziadni, M. S., Doherty, H. K., Lackner, J. M., Schubiner, H., & Lumley, M. A. (2017). Emotional awareness and expression training improves irritable bowel syndrome: A randomized controlled trial. Neurogastroenterology & Motility, 29(12), e13143. 10.1111/nmo.13143

43. Van Oudenhove, L., Törnblom, H., Störsrud, S., Tack, J., & Simrén, M. (2016). Depression and somatization are associated with increased postprandial symptoms in patients with irritable bowel syndrome. Gastroenterology, 150(4), 866–874. 10.1053/j.gastro.2015.11.010

44. Vasant, D. H., Paine, P. A., Black, C. J., Houghton, L. A., Everitt, H. A., Corsetti, M., Agrawal, A., Aziz, I., Farmer, A. D., Eugenicos, M. P., Moss-Morris, R., Yiannakou, Y., & Ford, A. C. (2021). British Society of Gastroenterology guidelines on the management of irritable bowel syndrome. Gut, 70(7), 1214–1240. 10.1136/gutjnl-2021-324598

45. von Elm, E., Altman, D. G., Egger, M., Pocock, S. J., Gøtzsche, P. C., & Vandenbroucke, J. P. (2007). The Strengthening the Reporting of Observational Studies in Epidemiology (STROBE) statement: Guidelines for reporting observational studies. The Lancet, 370(9596), 1453–1457. 10.1016/S0140-6736(07)61602-X

46. Vork, L., Keszthelyi, D., van Kuijk, S. M. J., Quetglas, E. G., Törnblom, H., Simrén, M., Aziz, Q., Corsetti, M., Tack, J., Mujagic, Z., Leue, C., Kruimel, J. W., & Masclee, A. A. M. (2020). Patient- specific stress-abdominal pain interaction in irritable bowel syndrome: An exploratory experience sampling method study. Clinical and Translational Gastroenterology, 11(7), e00209. 10.14309/ctg.0000000000000209

